# Durability and Cross-Neutralising Antibody Responses to Bundibugyo Virus following Zaire Ebolavirus-specific Prime and Boost Vaccinations

**DOI:** 10.64898/2026.12.22.26371164

**Authors:** Nirmegh Basu, Paola Fontannaz, Yoann Sarmiento, Markus Hoffmann, Laura Serrus, Queralt Seguin Estevez, Nicolas Hulo, Sophie Waldvogel Abramowski, Gary Kobinger, Arnaud M. Didierlaurent, Angela Huttner, Pauline Vetter, Stefan Pöhlmann, Christiane S. Eberhardt, Isabella Eckerle

## Abstract

**Background:** In the absence of a Bundibugyo virus (BDBV)-specific vaccine, the 2026 BDBV outbreak in the Democratic Republic of the Congo underlines the need for better understanding of the cross-reactive antibody responses elicited by existing vaccines designed against Zaire ebolavirus (EBOV), particularly the durability of these responses, and their capacity to be recalled by booster immunisation.

**Methods:** We assessed neutralising antibody responses against EBOV (1976)-GP and BDBV (2026)-GP using vesicular stomatitis virus-based pseudovirus neutralisation assays in three cohorts of EBOV vaccine recipients: 19 participants from the 2014 phase 1 trial of rVSVΔG-ZEBOV-GP, followed up for 5 years; 30 participants primed with rVSVΔG-ZEBOV-GP followed by an intradermal INO-4201 DNA-based vaccine booster; and four health-care workers primed and boosted with rVSVΔG-ZEBOV-GP. Mean interval between prime and boost was approximately 6.5 years.

**Findings:** Following a single dose of rVSVΔG-ZEBOV-GP, BDBV-neutralising titres peaked at day 84, with detectable responses in 7 out of 19 (36.8%) participants, before declining substantially, with detectable activity present in 2 out of 19 (10.5%) participants at each of years 2 and 5. Heterologous boosting with DNA-based vaccine increased the proportion of participants with detectable BDBV cross-neutralisation from 3 out of 30 (10.0%) before boosting to 17 out of 30 (56.7%) at day 14, although number of responders subsequently waned to 6 out of 30 (20.0%) by day 168. In the four individuals who received an rVSVΔG-ZEBOV-GP booster, BDBV neutralisation was detectable in all four at year 1.

**Interpretation:** Cross-neutralising antibody responses against BDBV following a single dose of rVSVΔG-ZEBOV-GP vaccination are detectable but limited in magnitude and durability. Booster vaccination can substantially increase these responses, although the extent and durability appear to differ according to vaccine regime. Although no direct inference about protection can be drawn from these data, boosting with an EBOV-specific vaccine may offer an interim measure to restore cross-neutralising antibodies until BDBV-specific vaccines become available.

## Introduction

The 2026 Bundibugyo virus (BDBV) disease outbreak in the Democratic Republic of the Congo (DRC) has brought renewed attention to the lack of licensed vaccines and therapeutics against orthoebolaviruses other than Zaire ebolavirus (EBOV). The outbreak, declared a Public Health Emergency of International Concern (PHEIC) by the World Health Organization (WHO) on 17^th^ May 2026, is the largest recorded outbreak of BDBV disease and the second-largest orthoebolavirus outbreak documented to date.^1^ The outbreak has resulted in 13,392 confirmed cases and 6,710 confirmed deaths (crude case fatality ratio: 50.1%) as of 15 December 2026.^2^

No specific vaccines are currently licensed for the prevention of BDBV disease. Several vaccine candidates based on a range of different platforms are currently being evaluated. The Tumaini phase 2/3 randomised, adaptive platform trial (NCT07842107) in DRC is evaluating the potential efficacy, safety and immunogenicity of multiple vaccines.^3^ These include rVSVΔG-ZEBOV-GP (Ervebo®), which is licensed against EBOV but is being investigated for possible cross-protection against BDBV,^4^ and BDBV-specific vaccine candidates: ChAdOx1 BDBV and mRNA-1469.^5^

Since the onset of the outbreak, an important question has been whether vaccines developed against EBOV could offer an interim countermeasure against other orthoebolaviruses, such as BDBV, while BDBV-specific vaccine candidates undergo clinical evaluation.^6^ The rVSVΔG-ZEBOV-GP, a recombinant vesicular stomatitis virus vaccine expressing the glycoprotein (GP) of the EBOV 1995 Kikwit strain, was first deployed during the 2014-2016 West African Ebola outbreak and was subsequently licensed as Ervebo®. It has since been widely deployed during subsequent EBOV outbreaks, through ring vaccination of contacts and frontline health-care workers.^7,8^ However, its indication is restricted for prevention of EBOV disease, and its ability to protect against antigenically distinct orthoebolaviruses, including BDBV, remains unknown. So far, no efficacy data against BDBV-2026 exists in humans. Although the GP proteins of EBOV and BDBV share antigenic features that could permit cross-reactive antibody recognition, the extent to which such responses translate into functional neutralisation or clinical protection is not established^9^. A WHO report from August 2026 mentions anecdotal reports of vaccinated health-care workers who nonetheless developed and survived BDBV disease, although no conclusions on vaccine efficacy or effectiveness can be drawn from such isolated reports.^4^

A few studies have assessed neutralisation of BDBV after EBOV vaccination. Hoffmann *et al* showed 3.5-3.6-fold decreased neutralising titres for BDBV in 10 rVSVΔG-ZEBOV-GP recipients 28 days and 180 days after primary vaccination, using a VSV-pseudotype neutralisation assay.^10^ In a separate study using authentic-virus neutralisation assays, Jain *et al.* detected BDBV cross-neutralisation in 10 of 19 participants vaccinated with Ervebo® approximately 11-16 months previously, with titres substantially lower than those against EBOV.^11^ Recently in a pre-print, Oostvogels *et al* reported on a subset of participants previously primed with Ervebo® who received a homologous booster in the EBO-BOOST trial (NCT06126822). Neutralising antibody responses were assessed using a biologically contained reporter virus. They found a peak number of participants (67%) responding at day 21, but decreasing already at month 6 for BDBV compared to EBOV.^12^

While these studies report BDBV cross-neutralising activity after Ervebo® vaccination, an important limitation of the available evidence is the relatively short duration of follow-up after primary vaccination, leaving the persistence of these responses over several years poorly characterised. This gap is particularly relevant for this outbreak given the large number of participants who received Ervebo® during previous Ebola outbreaks and the absence of an established routine booster schedule. Furthermore, whether waning cross-neutralising activity can be recalled by subsequent vaccination remains incompletely understood. A better understanding of the magnitude and durability of responses following homologous boosting, or heterologous boosting with an alternative vaccine platform is of interest, as it may offer an opportunity to rapidly restore cross-reactive responses to bridge the time until BDBV-specific vaccines are available.

Characterising immune responses against BDBV after rVSVΔG-ZEBOV-GP vaccination-including binding and neutralising antibodies, antibody-mediated functional responses, and cellular immunity are subsequently listed among the research priorities in WHO’s emergency guidance on the use of licensed Ebola vaccine during Bundibugyo virus disease outbreaks.^4^

We addressed part of these questions in three cohorts of vaccinated individuals, providing data on durability and recall of virus-specific antibody response, assessed by neutralisation assays for EBOV and BDBV.

## Methods

### Study cohorts and human samples

Serum and plasma samples were used from participants who were previously enrolled in EBOV vaccine studies conducted at the Geneva University Hospitals, Switzerland, with participant enrolment between November 2014 and May 2022 for the clinical trial cohorts and until November 2026 for cohort 3. Written informed consent for participation in the trials was obtained from all participants. All original studies, as well as the use of samples for the present analysis, were approved by the Cantonal Commission on Ethics in Human Research (CCER), Geneva (**Table 1**).

**Table 1.** Overview of the study cohorts.

| **Study cohorts** | **Participants (n)** | **Priming Vaccine/Exposure, Year** | **Booster Vaccine, Year** | **Sample Type; Timepoints** | **Ethics / Study identifier** |
|---|---|---|---|---|---|
| **Vaccinated Cohorts** |  |  |  |  |  |
| 1. Longitudinal rVSVΔG-ZEBOV-GP follow-up | 19 | Single dose rVSVΔG-ZEBOV-GP, 2014-15 | None | Serum; day 0 (baseline pre-vaccination), day 28, day 84, year 1, year 2, and year 5 after priming | CCER-14-221; NCT02287480,<sup>13</sup><br>CCER-2016-00918; NCT02933931<sup>14</sup><br>CCER-2026-01977 |
| 2. Heterologous INO-4201 DNA boost | 30 | rVSVΔG-ZEBOV-GP, 2014-15 | INO-4201, 2021 | Plasma; day 0 (pre-boost), day 14, and day 168 after booster | CCER-2020-02774; NCT04906629,<sup>15</sup><br>CCER-2026-01977 |
| 3. Homologous rVSVΔG-ZEBOV-GP booster | 4 | rVSVΔG-ZEBOV-GP, 2018-19 | rVSVΔG-ZEBOV-GP, 2025 | Plasma; day 0, day 45 or day 90, and year 1 after booster (according to participant availability) | CCER-2023-01667 |

Cohort 1 comprised participants (n=19) enrolled in the Geneva phase I clinical trials of rVSVΔG-ZEBOV-GP, an rVSV-based vaccine encoding the glycoprotein (GP) of the 1995 Kikwit strain of Zaire ebolavirus (CCER-14-221; NCT02287480)^13^, who subsequently joined a longitudinal observational follow-up assessing durability of vaccine-induced immunity up to five years (CCER-2016-00918; NCT02933931).^14^ Selection of samples for this study was based on availability, sufficient leftover sample volume for all time points, and receipt of at least 1x10^7^ PFU. Serum samples were collected at baseline (day 0, before vaccination), day 28, day 84, and at years 1, 2, and 5 post-vaccination. No participant reported ebolavirus exposure or received further ebolavirus vaccination between the timepoints studied.

Cohort 2 comprised participants (n=30) of the Boost-EBOV phase Ib randomised, double-blind clinical trial (CCER-2020-02774; NCT04906629)^15^, enrolled in 2021. Samples were selected from participants previously primed with ≥1x10^7^ PFU (n=18) or 3x10^5^ PFU (n=12) with available specimens at all study timepoints. All participants had previously received a single dose of rVSVΔG-ZEBOV-GP in the 2014 Geneva phase 1 trial or through a subsequent expanded-access programme. In the Boost-EBOV trial, participants received a heterologous investigational EBOV-GP-encoding DNA vaccine INO-4201 (1 mg, intradermal, followed by electroporation). INO-4201 contains a DNA plasmid (pGX4201) of 4988 base pairs encoding a synthetic consensus full-length GP derived from 14 sequences from Zaire ebolavirus outbreaks between 1976 and 2008.^16^ Plasma was collected before boosting (day 0) and on days 14 and 168 post-boost. Use of residual samples from cohorts 1 and 2 was approved by the CCER (CCER-2026-01977).

Cohort 3 comprised plasma from four health-care workers who received a primary rVSVΔG-ZEBOV-GP vaccination in 2018–19 and were revaccinated with rVSVΔG-ZEBOV-GP in 2025 before field deployment. Plasma was collected within the EVIDIX biobanking project (CCER-2023-01667) at day 0 before boosting (n=2), on day 45 or 90 (n=2) and at year 1 (n=4); not all individuals were sampled at the earlier timepoints.

Anonymised leftover convalescent plasma samples of two EBOV infected individuals served as assay positive controls. Both received therapeutic monoclonal antibody cocktails during acute illness and were sampled within two months of recovery (Supplementary Figure 4). Residual therapeutic antibodies may contribute to the neutralising activity measured in these samples. Therefore, these samples cannot inform on cross-neutralisation after natural infection but were only used as positive control samples for assay set-up. Research involving anonymised biological material falls outside the scope of the Swiss Federal Act on Research involving Human Beings, therefore separate consent was not required for use as assay positive control (BASEC Req-2026-01523).

All samples were heat-inactivated at 56 °C for 30 min.

### Cell lines

Vero E6 cells (ATCC CRL-1586; provided by V. Thiel, University of Bern) and HEK-293T (M. Hoffmann; ACC-635, DSMZ; RRID: CVCL 0063) were maintained in Dulbecco’s modified Eagle’s medium (DMEM; Gibco) supplemented with 10% fetal bovine serum (FBS; Gibco), 1x non-essential amino acids (Gibco), and 1% penicillin-streptomycin (Gibco) at 37°C, 5% CO_2_. Cells were routinely tested for mycoplasma contamination.

### Generation of VSV pseudovirus particles

Replication-deficient vesicular stomatitis virus pseudovirus particles (VSVpp) bearing the glycoprotein (GP) of Zaire ebolavirus (EBOV; 1976 Mayinga strain) or Bundibugyo virus (BDBV; 2026 outbreak isolate) were generated as described previously.^10^ The VSVpp encodes eGFP and firefly luciferase as reporters. Briefly, 293T cells were transfected with GP expression plasmids or a DsRed (negative control) plasmid by calcium phosphate transfection. At 24 h post-transfection, cells were inoculated with VSV-G-trans-complemented VSVΔG (eGFP/FLuc) (kindly provided by Gert Zimmer)^17^. After incubation for 1 h at 37°C, cells were washed and cultured in a medium containing anti-VSV-G antibody, except for VSV-G-expressing cells. Supernatants were harvested after 18 h, clarified by centrifugation at 4000 x g for 10 min, aliquoted and stored at -80°C for further use.

### Pseudovirus entry and titration

VSVpp infectivity was assessed in Vero E6 cells to obtain comparable infectious titres for neutralisation assays. Cells were seeded in 96-well plates at 1.5 × 10^4^ cells per well and inoculated with 100 μL per well of two-fold serially diluted VSVpp, in triplicate. At 18 h post-infection, culture medium was removed and cells were fixed with 4% formaldehyde in PBS for 1 h. The plates were then washed twice with 1X PBS and air-dried. eGFP-positive foci were quantified using the Mabtech IRIS FluoroSPOT reader (Apex software Version 1.1.56.125, Mabtech, Nacka Strand, Sweden).

### Pseudovirus neutralisation assay

Heat-inactivated plasma/serum samples were serially diluted three-fold in culture medium (1:5 initial starting dilution; 1:10 to 1:2,430 final dilution after pseudovirus addition) and incubated with equal volume of comparable focus-forming units (∼200 FFU) of VSVpp for 1 h at 37°C. VSVpp incubated in the absence of plasma/serum served as virus-only controls, whereas mock-infected cells served as background controls (blank). Following pre-incubation, 100 μL of virus-plasma/serum mixture was added to confluent Vero E6 monolayers in 96-well plates, in triplicates. Each plate was run with positive control plasma. Pseudovirus entry was quantified 18 h post-infection using the eGFP foci quantification described above. Neutralisation was calculated as the percentage reduction in VSVpp entry relative to the virus-only control (0% inhibition) after subtraction of blank. NT_50_ values were estimated by fitting a sigmoidal four-parameter logistic regression model. Samples that did not achieve 50% neutralisation at the lowest dilution tested (1:10) were assigned negative with an NT_50_ of 5 for downstream analyses.

### Quantification and statistical analysis

Statistical analyses were performed using GraphPad Prism version 11.0.2 (GraphPad Software). NT_50_ values below the assay cut-off (<10, lowest dilution tested) were assigned a value of 5. Responders were defined as NT_50_ ≥10. Neutralising titres were summarised as geometric mean titres (GMTs) with 95% confidence intervals. Longitudinal differences in NT_50_ titres across sampling timepoints were assessed separately for EBOV (1976)-GP and BDBV (2026)-GP using the Friedman’s test for repeated measures, followed by Dunn’s multiple-comparisons with adjusted P values. At each sampling timepoint, paired EBOV (1976)-GP and BDBV (2026)-GP neutralisation titres were compared using the two-tailed Wilcoxon matched-pairs signed-rank test, with P values adjusted for multiple comparisons using the Holm-Šídák method (α=0.05). With very small groups (homologous rVSVΔG-ZEBOV-GP booster cohort, n = 2 to 4) the confidence intervals are not informative, and the data are presented descriptively. A P_adj_ value of ≤0.05 was considered statistically significant. Significance was indicated as follows: ns, not significant; *P_adj_≤0.05; ** P_adj_ ≤0.01; *** P_adj_ ≤0.001; **** P_adj_ ≤0.0001.

## Results

### Long-term persistence of EBOV-specific neutralisation with limited cross-neutralisation of BDBV following single-dose rVSVΔG-ZEBOV-GP vaccination

To investigate the breadth and durability of cross-neutralising antibody responses following a single dose of rVSVΔG-ZEBOV-GP, VSVpp neutralisation against EBOV (1976) and BDBV (2026) was measured longitudinally in 19 participants (**Table 1**). Of these, 15 participants had received a dose of 1×10⁷ PFU and 4 had received 5×10⁷ PFU of the vaccine.

Neutralising antibody responses differed markedly between EBOV (1976) and BDBV (2026) (**Figure 1**). EBOV (1976)-specific neutralisation rose from baseline (GMT 5) to a peak at day 84 (GMT 17.2, 95% CI 10.0-29.5), corresponding to a 3.4-fold increase relative to baseline. Although the magnitude of neutralisation decreased following the day 84 peak, neutralising activity was sustained in 10 out of 19 (52.6%) participants at year 5 (GMT 10.4, 95% CI 7.1-15.2), indicating persistence of neutralising antibodies in approximately half of the cohort. Overall, 16 out of 19 participants showed detectable neutralising titres against EBOV (1976) at least once during follow-up timepoints, whereas three participants had no detectable neutralising activity against both EBOV (1976) and BDBV (2026) at any assessed timepoint (**Supplementary Table 2**). In comparison, cross-neutralising activity against BDBV (2026) was generally lower in magnitude and less sustained over time. The GMT peaked from baseline (GMT 5) to GMT 8.6 (95% CI 6.0-12.3) at day 84, with detectable activity in 7 out of 19 participants (36.8%). Thereafter, the GMT declined to 7.2 (95% CI 5.1-10.2) at year 1, 6.0 (95% CI 4.6-7.7) at year 2, and 5.8 (95% CI 4.7-7.1) at year 5, with detectable neutralisation maintained only in 2 out of 19 participants (10.5%) at the two later timepoints (**Supplementary Table 1**).

**Figure 1.**
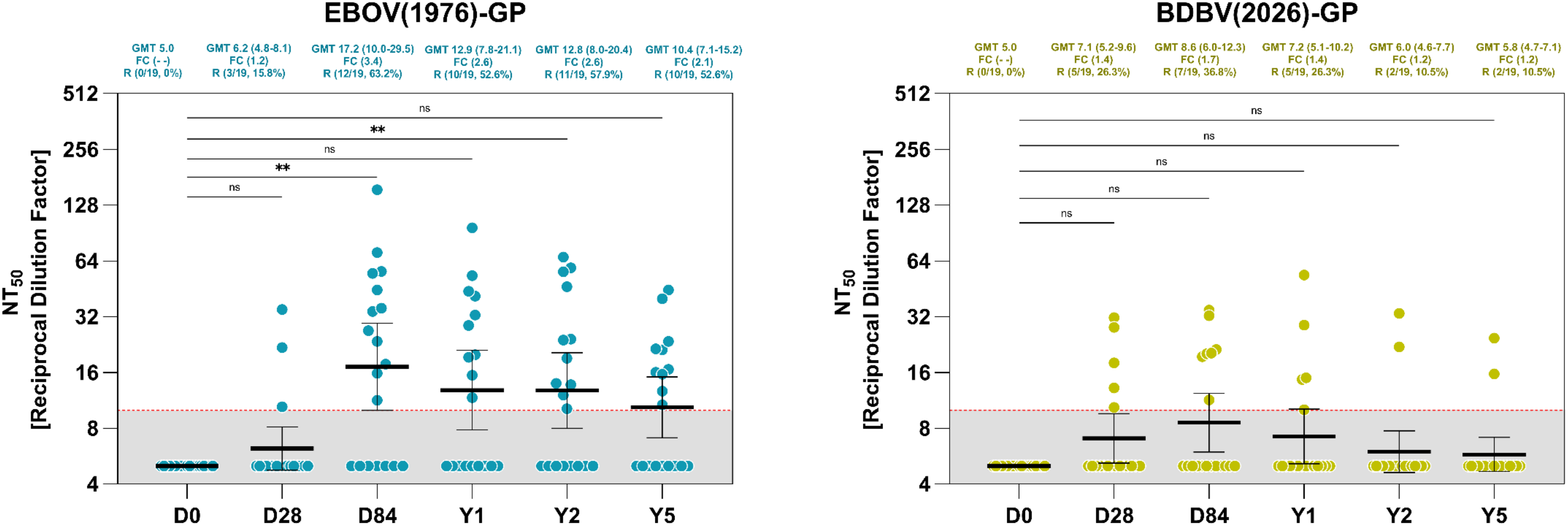
Longitudinal neutralising antibody responses against EBOV (1976)-GP and BDBV (2026)-GP following a single dose of rVSVΔG-ZEBOV-GP vaccine. Neutralising antibody titres (NT₅₀, reciprocal dilution factor) against EBOV (1976)-GP (teal) and BDBV (2026)-GP (yellow) were determined using an rVSV-based pseudovirus neutralisation assay. Serum samples were collected at day 0 (pre-vaccination baseline), day 28, day 84, year 1, year 2, and year 5 after a single dose of rVSVΔG-ZEBOV-GP (n = 19 at all timepoints). Each symbol represents one participant. Horizontal bars indicate the geometric mean titre (GMT) with error bars representing the 95% confidence interval (CI). Samples that did not yield a measurable NT₅₀ at the lowest serum dilution tested (1:10) were assigned an NT₅₀ of 5; the red dashed line marks the assay limit of detection (NT₅₀ = 10) and the shaded area denotes titres below this cut-off. Numerical values above the graphs indicate the GMT (95% CI), the fold change (FC) relative to day 0 (pre-vaccination baseline), and the responders (R; number and percentage of individuals with NT_50_ ≥ 10). Statistical significance across timepoints was analysed by Friedman’s test with Dunn’s multiple comparisons. (ns, not significant; *P_adj_≤0.05; ** P_adj_ ≤0.01; *** P_adj_ ≤0.001; **** P_adj_ ≤0.0001).

Paired longitudinal neutralisation titres against EBOV (1976) and BDBV (2026) were compared at each timepoint **(Supplementary Figure 1)**. At baseline (day 0), neutralisation was below the assay cut-off for both pseudoviruses in all participants. Direct comparison of neutralising titres between the two VSVpp demonstrated significantly greater EBOV (1976)-specific neutralisation than BDBV (2026) at day 84 (P_adj_= 0.0050), year 1 (P_adj_ = 0.0115), year 2 (P_adj_ = 0.0203), and year 5 (P_adj_ = 0.0272). Neutralisation of BDBV (2026) was approximately two-fold lower than neutralisation of EBOV (1976) from day 84 onwards, with a decline for the BDBV (2026) responders from 7 out of 19 at day 84 to 2 out of 19 by year 5 (EBOV: BDBV GMT ratio 2.0 at day 84, 1.8 at year 1, 2.1 at year 2, and 1.8 at year 5) **(Supplementary Table 1**).

Although a single-dose of rVSVΔG-ZEBOV-GP induced durable neutralisation against EBOV (1976), cross-neutralising activity against BDBV (2026) was comparatively modest and declined sharply during long-term follow-up.

### Heterologous DNA boosting enhances EBOV neutralisation with transient induction of BDBV cross-neutralisation

EBOV (1976)- and BDBV (2026)-specific neutralising titres were compared before and after heterologous DNA boosting in 30 participants (**Figure 2, Supplementary Table 1**). Approximately 6.5 years after primary vaccination with rVSVΔG-ZEBOV-GP, baseline EBOV (1976)-specific neutralising activity was still detected in 11 out of 30 participants (36.7%), with a GMT of 9.6 (95% CI 6.5-14.0), whereas BDBV (2026)-specific cross-neutralisation was detected in only 3 out of 30 participants (10.0%), with a GMT of 5.4 (95% CI 4.9-5.9). Boosting increased neutralising titres relative to pre-boost levels, but the two responses differed in durability. A peak in titre was observed at day 14 after boosting, with a 7.2-fold increase in GMT from baseline for EBOV (1976) and a 2-fold increase for BDBV(2026)-specific neutralisation; both increases were statistically significant compared with baseline (P_adj_ <0.0001 for EBOV and P_adj_ =0.0047 for BDBV). The divergence was most marked in the durability of the two responses. Between day 14 and day 168, the proportion of participants neutralising EBOV (1976) decreased from 93.3% to 86.7%, while the proportion with detectable neutralisation against BDBV (2026) fell sharply from 56.7% to only 20.0% **(Supplementary Table 1**), indicating that the boost expanded the virus-specific neutralising responses disproportionately within the same cohort. At each sampling timepoint, paired neutralisation titres were also assessed against the two glycoproteins (**Supplementary Figure 2**). By day 168, EBOV (1976)-specific neutralisation remained detectable in 26 out of 30 participants (86.7%), with a GMT of 22.6 (95% CI 16.0-32.0), whereas BDBV (2026) detection had fallen to 6 out of 30 (20.0%), with a GMT of 6.4 (95% CI 5.2-7.7). BDBV titres were significantly lower than EBOV titres at all three timepoints (P_adj_ =0.0009 pre-boost, P_adj_ <0.0001 at day 14, P_adj_ <0.0001 at day 168).

**Figure 2.**
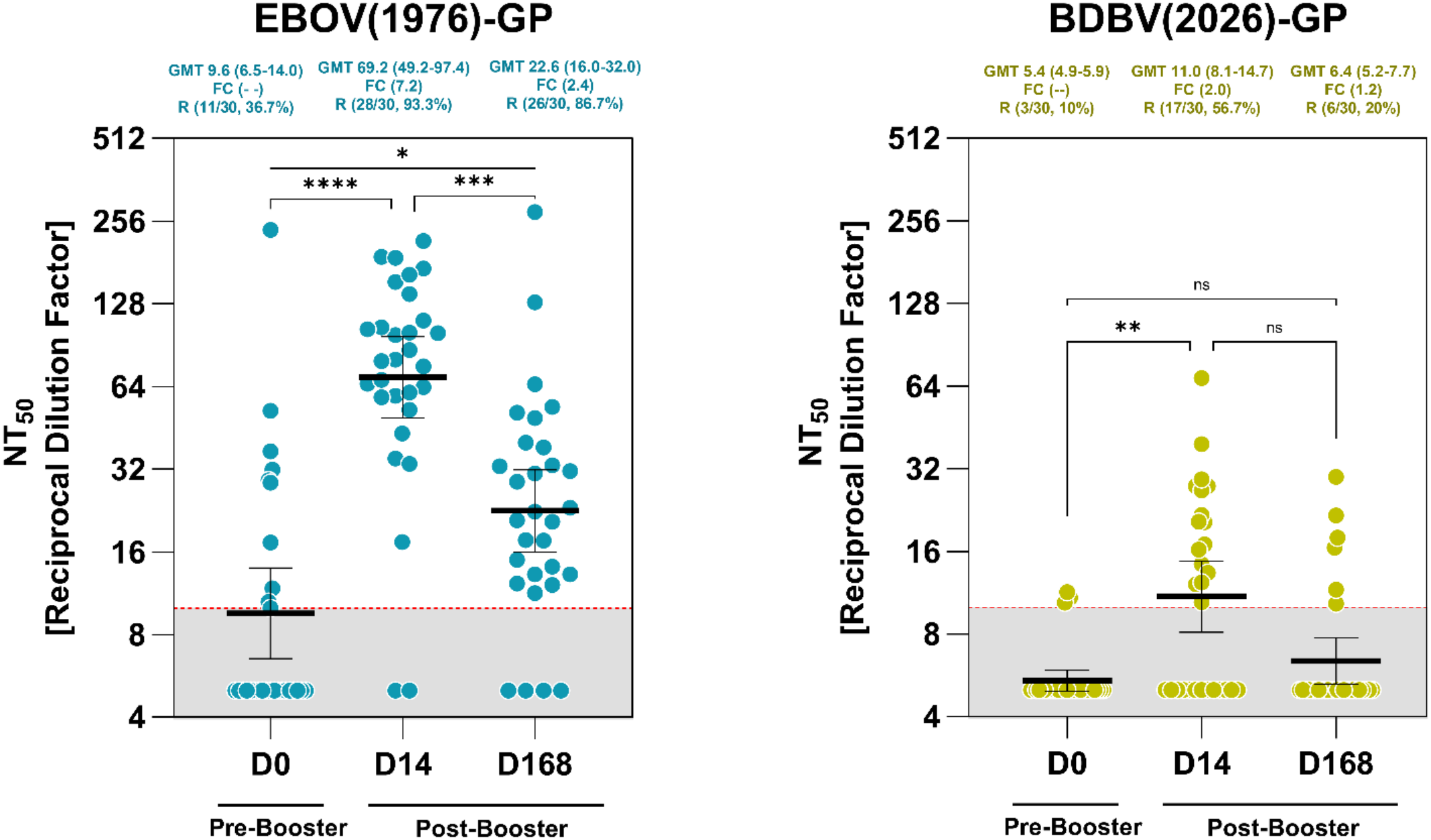
Longitudinal neutralising antibody responses against EBOV (1976)-GP and BDBV (2026)-GP following heterologous INO-4201 DNA booster in rVSVΔG-ZEBOV-GP primed individuals. Neutralising antibody titres (NT₅₀, reciprocal dilution factor) against EBOV (1976)-GP (teal) and BDBV (2026)-GP (yellow) were determined using an rVSV-based pseudovirus neutralisation assay at day 0 (pre-booster baseline), day 14, and day 168 post-DNA booster (n = 30). Each symbol represents one participant. Horizontal bars indicate the geometric mean titre (GMT) with error bars representing the 95% confidence interval (CI). Samples that did not yield a measurable NT₅₀ at the lowest plasma dilution tested (1:10) were assigned an NT₅₀ of 5; the red dashed line marks the assay limit of detection (NT₅₀ = 10) and the shaded area denotes titres below this cut-off. Numerical values above the graphs indicate the GMT (95% CI), the fold change (FC) relative to day 0 (pre-booster baseline), and the responders (R; number and percentage of individuals with NT₅₀ ≥ 10). Statistical significance across timepoints was analysed by Friedman’s test with Dunn’s multiple comparisons. (ns, not significant; *P_adj_≤0.05; ** P_adj_ ≤0.01; *** P_adj_ ≤0.001; **** P_adj_ ≤0.0001).

### Exploratory homologous boosting enhances neutralisation against both EBOV and BDBV

In an exploratory group of four health-care workers receiving a homologous booster with rVSVΔG-ZEBOV-GP approximately 6.5 years after priming (**Table 1**), neutralising titres against EBOV (1976) and BDBV (2026) were compared at each available timepoint **(Supplementary Figure 3A-B)**. Participants with a pre-boost sample (n=2) neutralised EBOV (1976) with GMT 33.4 and showed no neutralisation for BDBV (2026) prior to boosting. At Day 45 or day 90 (n=2, one participant at each timepoint), GMTs reached 1683.0 against EBOV (1976) and 274.4 against BDBV (2026), and at year 1 (n=4) the corresponding GMTs were 319.0 and 44.9, respectively. No inferential statistical comparisons were performed owing to the small cohort size.

## Discussion

In this study, we demonstrate BDBV cross-neutralising antibody responses in a subset of individuals up to five years after a single dose of rVSVΔG-ZEBOV-GP. We also observed increased BDBV cross-neutralisation following homologous and heterologous boosting against EBOV. However, the BDBV cross-neutralisation was limited both in magnitude and durability as compared to EBOV.

Our findings are consistent with the first report of BDBV cross-neutralisation following rVSVΔG-ZEBOV-GP vaccination, based on the same VSVpp system, by Hoffmann *et al*.^10^ All vaccinees (n=10) developed neutralising activity after 28 and 180 days for EBOV while none of the individuals neutralised either VSVpp before vaccination. Similarly, in our cohort, 16 out of 19 individuals demonstrated EBOV-specific neutralisation on at least one time point. BDBV neutralisation in their cohort was approximately 3.5-3.6-fold lower than EBOV neutralisation. In our cohort, the difference was approximately 2-fold from day 84 onwards, with the highest GMTs against both viruses observed at day 84. Observed differences should be considered in the context of the relatively small cohort sizes, differences in sampling timepoints, priming vaccine doses, and the use of different EBOV GP strains for neutralisation assays (Mayinga in our study and Makona in Hoffmann et al). Nevertheless, both studies demonstrate that rVSVΔG-ZEBOV-GP vaccination induces cross-neutralisation of BDBV, but at lower levels than EBOV neutralisation.

Evidence from authentic-virus neutralisation assays in BSL-4 conditions further supports these observations. Jain *et al* reported BDBV cross-neutralisation in 10 out of 19 individuals assessed approximately 11-16 months after Ervebo® vaccination, with titres 8.7-fold lower than those against EBOV.^11^ Interestingly, convalescent sera from EBOV survivors (Kikwit outbreak in 1995) all neutralised EBOV and BDBV in the early convalescent period. Hence, these findings provide evidence that cross-neutralisation can also be detected in authentic-virus neutralisation.

To the best of our knowledge, our study represents one of the longest longitudinal follow up for cross-neutralising antibodies after a single dose of rVSVΔG-ZEBOV-GP vaccination outside filovirus-endemic areas. Longitudinal evidence on BDBV antibody responses following rVSVΔG-ZEBOV-GP vaccination has also recently been reported in two outbreak-affected populations in the Democratic Republic of the Congo (DRC).^18^ In that study, BDBV GP seroreactivity was assessed using a multiplex pan-filovirus immunoassay to detect binding antibodies. Seroreactivity for BDBV was observed already at baseline in some individuals, and site-specific differences post-vaccination were observed during the study, with an increase in reactivity at one study site for BDBV with a peak at 21 days in 52% individuals early after vaccination, no such early increase was observed at another site, but occurred only later at 3.5 years with up to 35% of individuals. As the study was conducted in an area where filoviruses naturally occur, underlying, subclinical or unreported filovirus exposure may have had an additional effect on vaccine-induced antibodies, and authors conclude that better understanding of the significance of baseline seroreactivity and the impact on vaccine-induced immunity is needed. These findings complement our observation by providing evidence of long-term BDBV GP recognition in outbreak-affected populations, while our study specifically evaluates the persistence of neutralising activity in vaccine recipients outside filovirus-endemic areas.

Another study assessed binding antibodies against six filovirus glycoproteins by multiplex Luminex assay in 179 samples from West African study participants enrolled in the PREVAC randomised trial after vaccination with rVSVΔG-ZEBOV-GP, given as a single dose or as prime-boost, or with Ad26.ZEBOV/MVA-BN-Filo. Cross-reactive antibody responses against BDBV were detected across all vaccine formulations and at both time points, but remained consistently lower than EBOV responses.^19^

A key finding of our study was the increase in BDBV cross-neutralisation following heterologous INO-4201 DNA boosting approximately 6.5 years after primary rVSVΔG-ZEBOV-GP vaccination. Detectable BDBV neutralisation increased from 3 out of 30 participants before boosting to 17 out of 30 at day 14. Although the response declined by day 168, detectable activity remained in six participants. The increase was less pronounced and less sustained than that observed against EBOV but demonstrated that heterologous boosting can recall cross-neutralising activity several years after primary vaccination. The subsequent decline in BDBV cross-neutralisation is consistent with the one study so far investigating the effect of boosting, in which Ervebo® booster was administered to either Ervebo® (n=60) or ZABDENO®/MVABEA® (n=40) vaccinated individuals (EBO-BOOST, NCT06126822).^12^ Neutralising antibody responses were measured with a biologically contained reporter virus consisting of a ΔVP30-eGFP for both EBOV and BDBV. Titres for BDBV were 65% and 50% lower than EBOV at day 21 and month 6, respectively, in mixed-effects models adjusted for time since primary vaccination.

The exploratory rVSVΔG-ZEBOV-GP homologous booster cohort showed substantial increases in neutralisation against both glycoproteins. BDBV GMT reached 274.4 in the available early post-booster samples (day 45 or 90) and remained detectable in all four participants at year 1. These observations are encouraging; however, given the limited cohort size, and the differing availability of baseline and post-booster samples, these observations should be interpreted as exploratory evidence. Consequently, these findings are descriptive and cannot establish the relative durability of homologous boosting. Taken together with recent published studies, our findings suggest that the vaccination history preceding a booster might influence the magnitude of subsequently recalled cross-neutralising activity, and support further investigation of booster vaccination as an approach to increasing BDBV cross-neutralising activity in previously EBOV-vaccinated individuals.

The observed increase in cross-neutralisation following DNA boosting also supports continued investigation of alternative booster platforms. Virus-specific DNA vaccines, such as INO-4201, offer potential operational advantages over repeat administration of a live viral-vector vaccine and favourable temperature stability. INO-4201 was reported to remain stable for 36 months at 4°C, and clinical studies have demonstrated a favourable safety and tolerability profile.^15,16^ These characteristics could be advantageous for vaccine distribution and deployment in outbreak settings where maintaining an ultra-cold chain is challenging, but the requirement for electroporation introduces additional logistical considerations.

Our study has several limitations. First, neutralisation was assessed using replication-deficient VSV pseudoviruses rather than authentic viruses and therefore might not fully reproduce authentic ebolavirus infection. The EBOV glycoprotein used in the assay (Mayinga, 1976) differed from that encoded by the rVSVΔG-ZEBOV-GP vaccine (Kikwit, 1995) and INO-4201 (consensus EBOV GP). The homologous booster cohort consisted only of four individuals. Sample material also differed between cohorts, with serum available for the longitudinal cohort and plasma for the boosted cohorts and positive controls. Accordingly, titres are only compared within, and not between cohorts. Furthermore, our study cannot inform on protection, especially in the absence of a correlate of protection for BDBV. Also, other components of the immune response contribute to protection from and control of BDBV disease, such as cellular immunity and non-neutralising antibody functions, which we did not investigate in our study.

In summary, our study demonstrates that EBOV vaccination induces cross-neutralising activity against BDBV, albeit at lower levels and with less persistence than EBOV neutralisation. Importantly, both heterologous DNA and homologous boosting were associated with increased BDBV-neutralising activity, supporting further investigation of booster strategies and alternative vaccine platforms. Whether these responses provide meaningful protection against BDBV disease remains unknown. Nevertheless, the limited magnitude and durability of cross-neutralisation observed in our study reinforce the need for vaccines specifically targeting BDBV.

Nearly two decades after its discovery, BDBV still has no specific vaccine, no specific treatment and a limited knowledge on virus biology. This underscores the need to develop medical countermeasures before and between epidemics rather than during them, in line with the broad, virus-family-level research agenda set out in WHO’s 2024 pathogen prioritisation framework.^20^ The development and evaluation of strain-specific vaccines should therefore remain a priority, alongside the investigation of broadly protective vaccine strategies targeting multiple ebolavirus species.

## Data Availability

Individual-level raw data underlying virus neutralisation data can be shared upon request.

## Acknowledgements

We thank Romain Drissi, Centre de Transfusion Sanguine, HUG, Camille Escadafal, HUG and Khadija Samir, Centre for Vaccinology for their assistance and the READS Facility, University of Geneva, for providing access to plate-reader and technical support; the Centre for Clinical Research of the Geneva University Hospitals and Faculty of Medicine for its work supporting data collection in the rVSV-ZEBOV and INO-4201 clinical trials. We also thank Isabelle Arm-Vernez, Krisztina Hosszu Fellous, Joel Luder, Ana Rita Goncalves Cabecinhas and the other members of the Laboratory of Virology (Geneva University Hospitals) for sample processing. We thank Benjamin Meyer (Centre for Vaccinology) for their inputs to the study.

## Ethics statement

The Cantonal Commission on Ethics in Human Research (CCER), Geneva, Switzerland, gave ethical approval for this work (Approval numbers: CCER-14-221, CCER-2016-00918, CCER-2020-02774, CCER-2023-01667, CCER-2026-01977). The Cantonal Commission on Ethics in Human Research (CCER), Geneva, Switzerland, waived ethical approval for the use of anonymized left over material to be used as assay positive control (Request for clarification of responsibility for Swiss Federal Act on Research involving Human Beings, Request Nr. BASEC Req-2026-01523). National Clinical Trial (NCT) numbers: NCT02287480; NCT02933931; NCT04906629.

## Author contributions

Conceptualisation: NB, IE, CSE. Methodology: NB, PF, MH, SP, AMD, IE, CSE. Validation: NB, PF, IE, CSE. Formal analysis: NB, PF, NH. Investigation : NB, YS, PF, LS. Resources : MH, QSE, SWA, GK, AH, PV, SP, CSE. Data curation: NB, IE, CSE. Writing - original draft: NB, IE. Writing- review & editing: all authors. Visualization: NB. Supervision: IE, CSE. Project administration: IE, CSE. Funding acquisition: IE, CSE.

## Statement on the use of AI

During the preparation of this manuscript the authors used Claude (Opus 5.5, Anthropic) to assist with improving sentence structure and to check consistency between text, table, and figures. After using this service, the authors reviewed, edited, and verified all content and take full responsibility for the content of the publication.

## Supplementary appendix

**Supplementary Table 1.** Neutralising antibody responses against EBOV (1976) and BDBV (2026) in the Longitudinal and Heterologous Booster Cohorts.

| **Study cohort (n)** | **Sampling timepoint** | **EBOV neutralisation : GMT (95% CI)** | **BDBV neutralisation : GMT (95% CI)** | **% of Individuals showing EBOV neutralising titres x/n (%)** | **% of Individuals showing BDBV neutralising titres x/n (%)** | **EBOV:BDBV GMT** |
|---|---|---|---|---|---|---|
| 1. Longitudinal rVSVΔG-ZEBOV-GP follow-up (n=19) | Day 0 (baseline pre-vaccination) | 5.0 | 5.0 | 0/19 (0%) | 0/19 (0%) | 1.0 |
|  | Day 28 | 6.2 (4.8-8.1) | 7.1 (5.2-9.6) | 3/19 (15.8%) | 5/19 (26.3%) | 0.9 |
|  | Day 84 | 17.2 (10.0-29.5) | 8.6 (6.0-12.3) | 12/19 (63.2%) | 7/19 (36.8%) | 2.0 |
|  | Year 1 | 12.9 (7.8-21.1) | 7.2 (5.1-10.2) | 10/19 (52.6%) | 5/19 (26.3%) | 1.8 |
|  | Year 2 | 12.8 (8.0-20.4) | 6.0 (4.6-7.7) | 11/19 (57.9%) | 2/19 (10.5%) | 2.1 |
|  | Year 5 | 10.4 (7.1-15.2) | 5.8 (4.7-7.1) | 10/19 (52.6%) | 2/19 (10.5%) | 1.8 |
| 2. Heterologous INO-4201 DNA boost (n=30) | Day 0 (baseline pre-booster) | 9.6 (6.5-14.0) | 5.4 (4.9-5.9) | 11/30 (36.7%) | 3/30 (10.0%) | 1.8 |
|  | Day 14 | 69.2 (49.2-97.4) | 11.0 (8.1-14.7) | 28/30 (93.3%) | 17/30 (56.7%) | 6.3 |
|  | Day 168 | 22.6 (16.0-32.0) | 6.4 (5.2-7.7) | 26/30 (86.7%) | 6/30 (20.0%) | 3.5 |

**Supplementary Table 2.** Longitudinal Assessment of EBOV (1976) and BDBV (2026) Neutralisation Responders in the Longitudinal and Heterologous Booster Cohorts.

| **Study cohort (n)** | **Sampling timepoints** | **VSVpp** | **D0 (baseline) responders** | **Responders\* at all post-vaccination/booster timepoints, x/n (%)** | **Responders at ≥1 post-vaccination/booster timepoint, x/n (%)** | **Never responded, x/n (%)** |
|---|---|---|---|---|---|---|
| 1. Longitudinal rVSVΔG-ZEBOV-GP follow-up (n=19) | Day 0 (baseline pre-vaccination), day 28, day 84, year 1, year 2, year 5 | EBOV (1976)-GP | 0/19 (0.0%) | 1/19 (5.3%) | 16/19 (84.2%) | 3/19 (15.8%) |
|  |  | BDBV (2026)-GP | 0/19 (0.0%) | 0/19 (0.0%) | 12/19 (63.2%) | 7/19 (36.8%) |
| 2. Heterologous INO-4201 DNA boost (n=30) | Day 0 (baseline pre-booster), day 14, day 168 | EBOV (1976)-GP | 11/30 (36.7%) | 25/30 (83.3%) | 29/30 (96.7%) | 1/30 (3.3%) |
|  |  | BDBV (2026)-GP | 3/30 (10.0%) | 5/30 (16.7%) | 18/30 (60.0%) | 12/30 (40.0%) |

\* Responders are defined as participants with NT<sub>50</sub> ≥10.

**Supplementary Figure 1.**
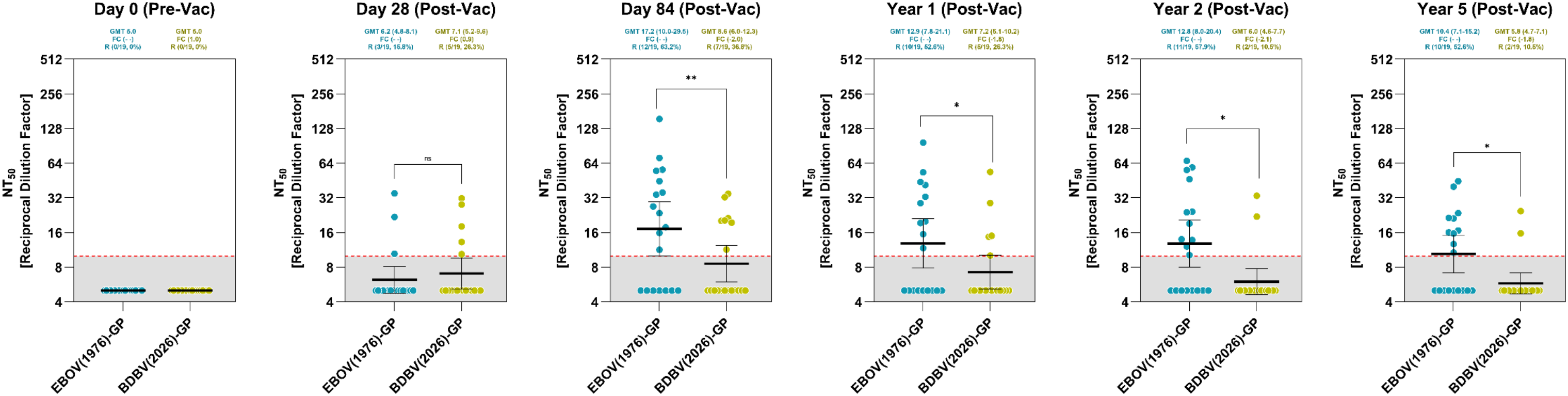
Paired longitudinal neutralisation titres against EBOV (1976)-GP and BDBV (2026)-GP following a single dose of rVSVΔG-ZEBOV-GP vaccine. Neutralising antibody titres (NT₅₀, reciprocal dilution factor) against EBOV (1976)-GP (teal) and BDBV (2026)-GP (yellow) were determined using an rVSV-based pseudovirus neutralisation assay. Serum samples were collected at day 0 (pre-vaccination baseline), day 28, day 84, year 1, year 2 and year 5 after a single dose of rVSVΔG-ZEBOV-GP (n = 19 at all timepoints). Each symbol represents one participant. Horizontal bars indicate the geometric mean titre (GMT) with error bars representing the 95% confidence interval (CI). Samples that did not yield a measurable NT₅₀ at the lowest serum dilution tested (1:10) were assigned an NT₅₀ of 5; the red dashed line marks the assay limit of detection (NT₅₀ = 10) and the shaded area denotes titres below this cut-off. Numerical values above the graphs indicate the GMT (95% CI), the fold change (FC) relative to EBOV (1976)-GP, and the responders (R; number and percentage of individuals with NT_50_ ≥ 10). Statistical significance was assessed by two-tailed Wilcoxon matched-pairs signed rank test with P values corrected for multiple comparisons by Holm-Šídák method. (ns, not significant; *P_adj_≤0.05; ** P_adj_ ≤0.01; *** P_adj_ ≤0.001; **** P_adj_ ≤0.0001).

**Supplementary Figure 2.**
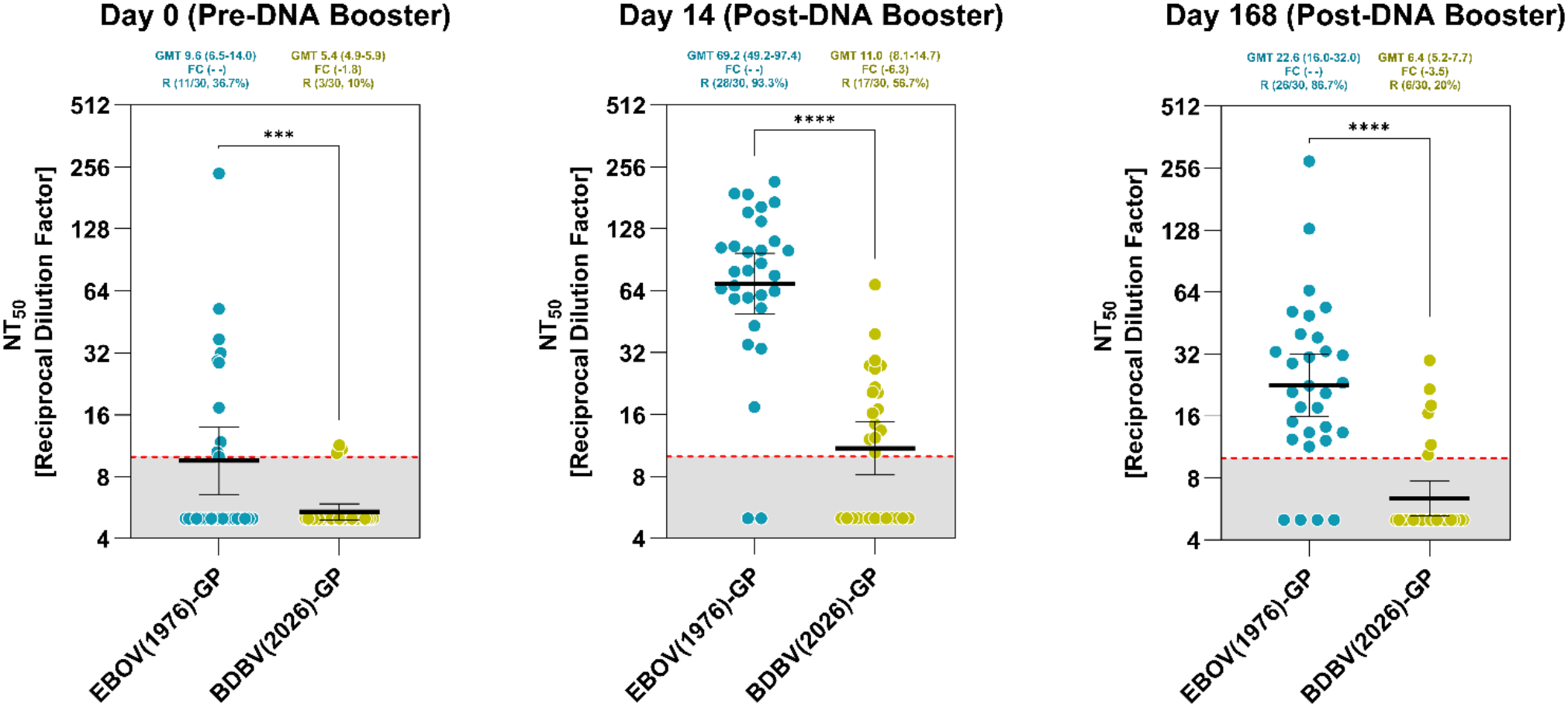
Paired longitudinal neutralisation titres against EBOV (1976)-GP and BDBV (2026)-GP following heterologous INO-4201 DNA booster in rVSVΔG-ZEBOV-GP primed individuals. Neutralising antibody titres (NT₅₀, reciprocal dilution factor) against EBOV (1976)-GP (teal) and BDBV (2026)-GP (yellow) were determined using an rVSV-based pseudovirus neutralisation assay at day 0 (pre-booster baseline), day 14 and day 168 post-DNA booster (n = 30). Each symbol represents one participant. Horizontal bars indicate the geometric mean titre (GMT) with error bars representing the 95% confidence interval (CI). Samples that did not yield a measurable NT₅₀ at the lowest plasma dilution tested (1:10) were assigned an NT₅₀ of 5; the red dashed line marks the assay limit of detection (NT₅₀ = 10) and the shaded area denotes titres below this cut-off. Numerical values above the graphs indicate the GMT (95% CI), the fold change (FC) relative to EBOV (1976)-GP, and the responders (R; number and percentage of individuals with NT_50_ ≥ 10). Statistical significance was assessed by two-tailed Wilcoxon matched-pairs signed rank test with P values corrected for multiple comparisons by Holm-Šídák method. (ns, not significant; *P_adj_≤0.05; ** P_adj_ ≤0.01; *** P_adj_ ≤0.001; **** P_adj_ ≤0.0001).

**Supplementary Figure 3.**
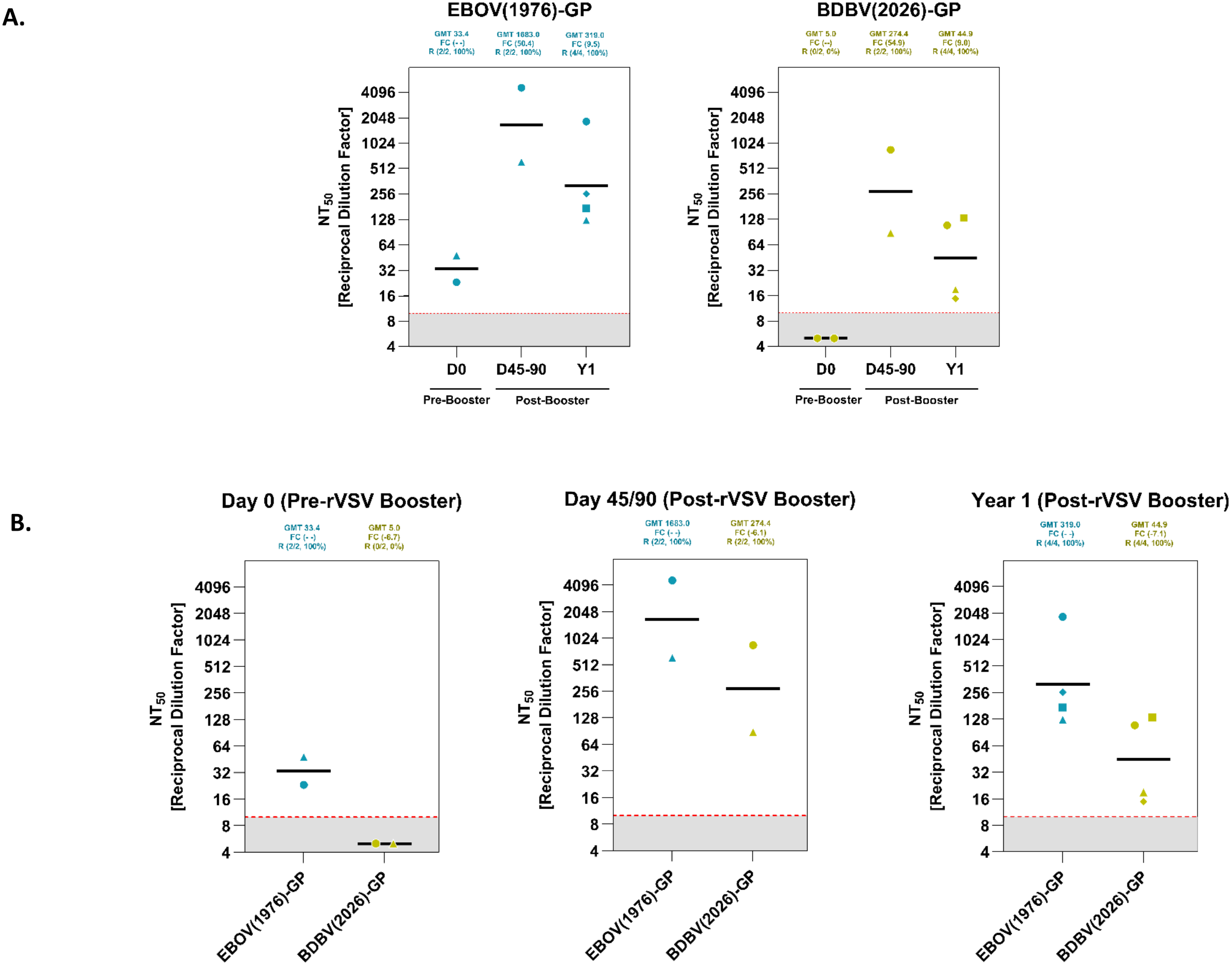
Neutralising antibody responses against EBOV (1976)-GP and BDBV (2026)-GP following homologous rVSVΔG-ZEBOV-GP booster in previously vaccinated individuals. Neutralising antibody titres (NT₅₀, reciprocal dilution factor) against EBOV (1976)-GP (teal) and BDBV (2026)-GP (yellow) were determined using an rVSV-based pseudovirus neutralisation assay in plasma samples collected at day 0 (pre-rVSV booster, n=2), day 45 or day 90 (n=2) and year 1 (n=4) post-rVSV booster. Each symbol represents one participant, with symbol shape identifying individual participants. Samples that did not yield a measurable NT₅₀ at the lowest plasma dilution tested (1:10) were assigned an NT₅₀ of 5; the red dashed line marks the assay limit of detection (NT₅₀ = 10) and the grey shaded area denotes titres below this cut-off. Numerical values above each panel indicate the geometric mean titre (GMT), the fold change (FC) relative to day 0 (Sup. Fig. 3A) or EBOV (1976)-GP (Sup. Fig. 3B), and the responders (R; number and percentage of individuals with NT₅₀ ≥ 10). No inferential statistical comparisons were performed owing to the small cohort size. **(A)** Longitudinal neutralising antibody responses against EBOV (1976)-GP and BDBV (2026)-GP. **(B)** Paired EBOV (1976)-GP and BDBV (2026)-GP neutralisation titres at each available timepoint

**Supplementary Figure 4.**
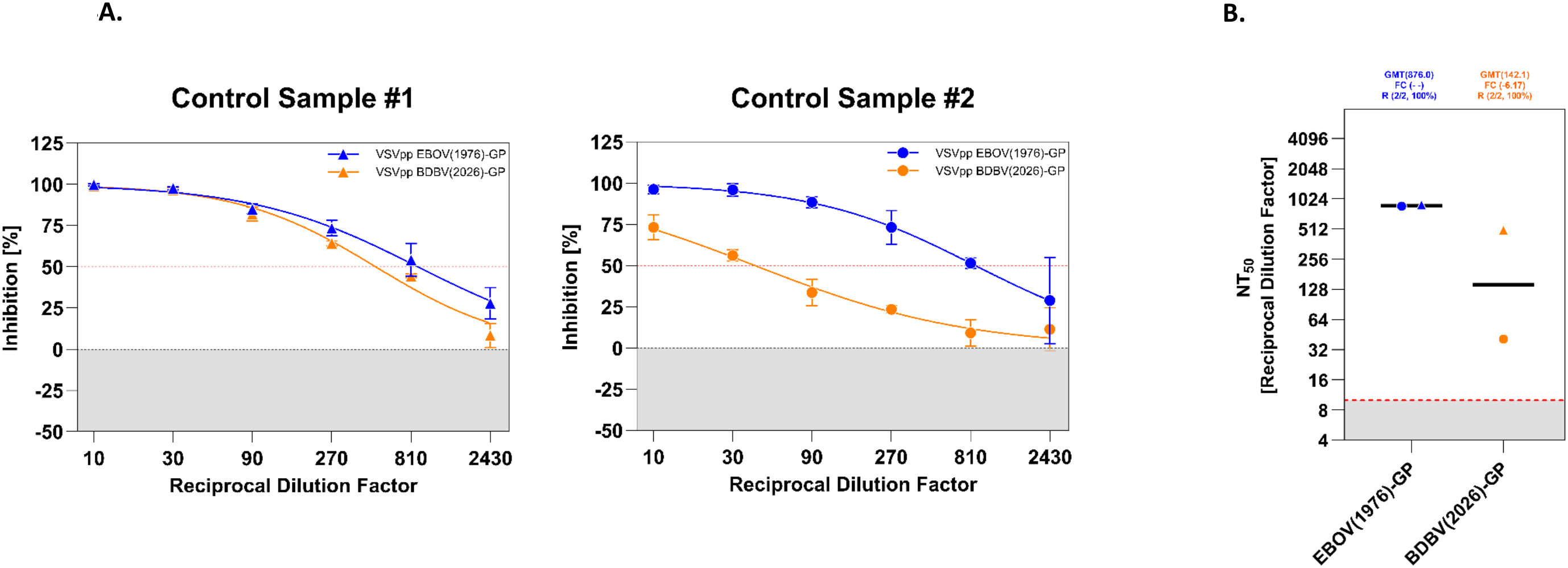
Neutralisation of EBOV (1976)-GP and BDBV (2026)-GP pseudoviruses with positive controls (Control Sample #1-triangle, Control Sample #2-circle). **(A)** Neutralisation curves showing percentage inhibition of VSVpp bearing EBOV (1976)-GP (blue) or BDBV (2026)-GP (orange) by positive control plasma. Plasma samples were tested in three-fold serial dilutions from 1:10 to 1:2430. Symbols represent mean ± SD, and curves were fitted using four-parameter logistic regression. The red dotted line indicates 50% inhibition. **(B)** Corresponding neutralisation titres (NT₅₀) interpolated from the curves in panel A. Symbols represent two different positive control samples. Horizontal bars indicate geometric mean titres (GMTs). Numerical annotations indicate GMTs, fold changes (FC) relative to EBOV (1976)-GP, and responders (R). The red dashed line marks the assay limit of detection (NT₅₀ = 10) and the grey shaded area denotes titres below this cut-off.

## References

1. World Health Organization (17 May 2026). Disease Outbreak News; Bundibugyo Virus Disease, Democratic Republic of the Congo and Uganda. https://www.who.int/emergencies/disease-outbreak-news/item/2026-DON602 (accessed Dec 12, 2026).

2. World Health Organization (18 December 2026). Disease Outbreak News; Bundibugyo Virus Disease in the Democratic Republic of the Congo. https://www.who.int/emergencies/disease-outbreak-news/item/2026-DON636 (accessed Dec 21, 2026).

3. Geertruyden JPV. A Phase 2/3 Randomized, Controlled, Adaptive Platform Trial to Evaluate the Efficacy, Safety, and Immunogenicity of Vaccine Candidates Against Bundibugyo Virus Disease (BVD) in Contacts of Cases. clinicaltrials.gov; NCT07842107, 2026, https://clinicaltrials.gov/study/NCT07842107 (accessed Dec 12, 2026).

4. WHO emergency guidance on the use of licensed Ebola vaccine during Bundibugyo virus disease outbreaks, 31 August 2026. Geneva: World Health Organization 10.2471/B09884.

5. Fourth, fifth, sixth and seventh meetings of the WHO Technical Advisory Group on candidate vaccine prioritization (TAG–CVP) for Bundibugyo virus disease outbreak response: meeting report, 1 September, 19 October, 22 October and 2 November 2026. Geneva: World Health Organization, 2026 DOI:10.2471/B09970.

6 Kuppalli K, Lokudu R, Azman AS, et al. Reconsidering the rVSVΔG-ZEBOV-GP vaccine during the 2026 Bundibugyo virus outbreak. The Lancet Infectious Diseases 2026; 26: 875–7.

7 Muyembe JJ, Pan H, Peto R, et al. Ebola Outbreak Response in the DRC with rVSV-ZEBOV-GP Ring Vaccination. New England Journal of Medicine 2024; 391: 2327–36.

8 Gsell PS, Camacho A, Kucharski AJ, et al. Ring vaccination with rVSV-ZEBOV under expanded access in response to an outbreak of Ebola virus disease in Guinea, 2016: an operational and vaccine safety report. The Lancet Infectious Diseases 2017; 17: 1276–84.

9 Sullivan NJ. Bundibugyo Virus Disease in 2026 — Clinical and Public Health Responses. New England Journal of Medicine 2026; 395: 278–89.

10 Hoffmann M, Shandheep A, Pavlou A, et al. Pseudovirus-based analysis of host cell entry and vaccine-induced neutralisation of Bundibugyo virus. The Lancet Infectious Diseases 2026; 26: e330–1.

11 Jain S, Morgan L, Choi M, et al. Cross-neutralisation of authentic Ebola virus and Bundibugyo virus following natural infection or Ervebo vaccination. The Lancet Infectious Diseases 2026; 26: e502–3.

12 Oostvogels S, Kahusu CM, Michiels J, et al. Cross-neutralization of Bundibugyo virus following Ebola virus booster vaccination. *medRxiv* 2026; : 2026.11.23.26368389.

13. Siegrist CA. A Phase I/II Dose-finding Randomized, Single-center, Double-blind, Placebo-controlled Safety and Immunogenicity Trial of the Vesicular Stomatitis Virus-vectored Zaire Ebola Candidate Vaccine BPSC1001 (VSVΔG-ZEBOV) in Healthy Adults. clinicaltrials.gov; NCT02287480, 2023, https://clinicaltrials.gov/study/NCT02287480 (accessed Dec 14, 2026).

14. Siegrist CA. Long-term Immune Durability After Vaccination With the Vesicular Stomatitis Virus-vectored Zaire Ebola Candidate Vaccine (VSV-EBOV): a Prospective Observational Cohort Study. clinicaltrials.gov; NCT02933931, 2021, https://clinicaltrials.gov/study/NCT02933931 (accessed Dec 14, 2026).

15. Huttner A. Phase Ib, Placebo-controlled Randomized Clinical Trial to Evaluate the Safety, Tolerability and Immunogenicity of INO-4201 Followed by Electroporation as a Booster Vaccination in Healthy Volunteers Who Have Previously Received the VSV-ZEBOV Vaccine. clinicaltrials.gov; NCT04906629, 2022 https://clinicaltrials.gov/study/NCT04906629 (accessed Dec 16, 2026).

16 Tebas P, Kraynyak KA, Patel A, et al. Intradermal SynCon® Ebola GP DNA Vaccine Is Temperature Stable and Safely Demonstrates Cellular and Humoral Immunogenicity Advantages in Healthy Volunteers. J Infect Dis 2019; 220: 400–10.

17 Berger Rentsch M, Zimmer G. A vesicular stomatitis virus replicon-based bioassay for the rapid and sensitive determination of multi-species type I interferon. PLoS One 2011; 6: e25858.

18 Halbrook M, Merritt S, Hoff NA, et al. Bundibugyo virus glycoprotein seroreactivity following recombinant vesicular stomatitis virus–Zaire Ebola virus glycoprotein vaccination in outbreak-affected populations of the Democratic Republic of the Congo: a longitudinal cohort study. The Lancet 2026; 408: 1019–28.

19 Lhomme E, Wiedemann A, Ayouba A, et al. Cross-Reactive Bundibugyo Antibody Responses after Receipt of Licensed Ebola Vaccines. New England Journal of Medicine 2026; 395: 612–5.

20 Pathogens prioritization: a scientific framework for epidemic and pandemic research preparedness. Geneva: World Health Organization, 2024 https://www.who.int/publications/m/item/pathogens-prioritization-a-scientific-framework-for-epidemic-and-pandemic-research-preparedness (accessed Dec 14, 2026).

